# Resting-State Network Connectivity Correlates of Basic-Self Disturbance in Clinical High-Risk for Psychosis

**DOI:** 10.64898/2026.12.10.26370189

**Authors:** Saampras Ganesan, Kelly Allott, Christopher G Davey, Lukasz Gaweda, Elizabeth Haris, Danny Koren, Marija Krcmar, Suzie Lavoie, Antoine Lutz, Masaya Misaki, Graham K. Murray, Josef Parnas, Andrea Polari, Andreas R Rasmussen, Louis Sass, Cassandra Wannan, Thomas Whitford, Stephen J. Wood, Rene Kahn, John Kane, Carrie E. Bearden, Patrick D. McGorry, Martha E. Shenton, Scott W. Woods, Accelerating Medicines Partnership® Schizophrenia (AMP-SCZ), Andrew Zalesky, Vanessa Cropley, Barnaby Nelson

## Abstract

**Background and Hypothesis:** Basic-self disturbance (BSD), an alteration of prereflective sense of self, is a proposed vulnerability phenotype for schizophrenia predicting psychosis onset in individuals at clinical high risk (CHR) for psychosis. Its neural correlates remain poorly characterized. To address this, we conducted an exploratory whole-brain analysis, expecting BSD severity to relate to connectivity across multiple large-scale networks, including the default-mode network (DMN).

**Study Design:** Lifetime BSD was assessed with the Examination of Anomalous Self-Experience (EASE) in 109 CHR participants. Functional network connectivity (FNC) among 11 networks was derived from 20-minute resting-state functional magnetic resonance imaging using participant-level spatially constrained independent component analysis. Partial Spearman correlations and analyses of covariance related FNC to total and domain-level EASE scores. Significant connections were then compared between CHR participants and 79 community controls.

**Study Results:** Greater overall BSD severity was associated with weaker visual–right central executive network (CEN) anticorrelation (ρ=0.34, FWE-corrected p=0.019). In exploratory FDR-corrected analyses, this connection tracked two EASE domains: *Cognition and Stream of Consciousness*, and *Self-Awareness and Presence*. The former was also linked to weaker limbic–cerebellar anticorrelation, which was weaker in CHR than controls (d=0.37, p=0.025). These effects survived adjustment for lifetime psychotropic medication use and current comorbid diagnoses. No DMN connection survived correction for multiple comparisons.

**Conclusions:** Lifetime BSD in CHR was linked to reduced visual–executive network segregation and altered limbic–cerebellar coordination. These patterns may reflect a disturbance in which perception and thought become objects of heightened awareness, losing their tacit integration with self-presence.

## Introduction

The basic self is the immediate, prereflective sense of being the subject (“I”) of experience, lending thoughts, perceptions, and actions their tacit quality of “mineness”^1,2^. Basic-self disturbance (BSD) alters this sense and one’s engagement with the world, and comprises three interconnected features: (i) hyperreflexivity, a heightened awareness of processes that normally remain tacit, across perception, thought, emotion, action, and bodily experience; (ii) altered self-presence, a disturbance in the sense of being a subject of awareness and agency; and (iii) disturbed cognitive–perceptual grip, a change in how coherent, familiar, and meaningful experience feels^1,3–7^.

BSD is a proposed core vulnerability phenotype for schizophrenia-spectrum disorders^1,2,6,8,9^. Interview-assessed BSD is elevated in these disorders and in clinical high risk (CHR) for psychosis, relative to other psychiatric conditions^10,11^, and is largely trait-like^7,12–15^, although individual trajectories can vary^16,17^. BSD predicts psychosis onset^18,19^, schizophrenia-spectrum diagnoses^15,20^, non-remission, and poorer recovery^17,21,22^, the latter especially when BSD persists^23^. Its gold-standard assessment is the Examination of Anomalous Self-Experience (EASE), a semi-structured interview covering five experiential domains^24^.

Characterizing the neural correlates of BSD in CHR could clarify its neurobiology, inform early detection and prevention^25^, and yield objective markers complementing time- and training-intensive phenomenological assessment. However, these correlates remain poorly understood. In CHR, greater self-reported BSD correlated with weaker resting-state connectivity between the cerebellum and pre-supplementary motor cortex (n=33)^26^, and anterior cingulate volumes were smaller than in controls and inversely related to EASE scores (n=31)^27^. In another CHR study, ventromedial prefrontal activation during self-referential judgments was reduced relative to controls but unrelated to EASE severity^28^. In 47 CHR and early-prodromal participants, loss of medial–right dorsolateral prefrontal anticorrelation was linked to body perception disturbances, a basic symptom overlapping with BSD^29^. Thus, CHR findings are sparse and inconsistent, with positive findings implicating disparate regions.

Schizophrenia-spectrum findings on BSD and related self-experience are similarly heterogeneous. A meta-analysis of 14 task-fMRI studies of self-processing found reduced thalamic, dorsal anterior cingulate, and dorsomedial prefrontal activation during self-processing tasks in patients vs. controls, although the tasks probed the self broadly rather than basic-self specifically30. In first-episode schizophrenia, right ventral premotor–posterior cingulate cortex (PCC) connectivity was stronger than in controls and correlated with basic symptom severity^31^. A 7 Tesla fMRI study linked EASE-assessed BSD to lower rostral PCC activity during a task approximating prereflective self-processing without reporting physiological-noise correction^32^, a critical limitation at high field fMRI^33^. A systematic review linked schizophrenia BSD to altered interactions among the default-mode network (DMN), salience network, and central executive network (CEN)^34^, but drew largely on electrophysiological findings and a single DMN-restricted fMRI study^35^. Collectively, these studies implicate DMN regions, but BSD-specific evidence remains scarce and methodologically limited.

Many neuroimaging studies have not adequately distinguished basic from reflective or narrative levels of self, leaving BSD understudied. Where BSD has been examined, small samples (n<50), heterogeneous measures, and *a priori* region selection have precluded a coherent neural account. This gap is widest in CHR, while the tentative DMN convergence in schizophrenia-spectrum samples may be confounded by illness-related changes, co-occurring symptoms, and antipsychotic exposure^36^. Across levels of self-processing, alterations in schizophrenia span transmodal and unimodal sensory regions^37^, suggesting BSD-related changes may be similarly distributed, warranting whole-brain approaches. Domain-level EASE correlates also remain largely unexplored.

Here, we examined associations between lifetime EASE-assessed BSD and whole-brain resting-state functional network connectivity (FNC) in the largest CHR fMRI study of BSD to date (n=109). Beyond sample size, our study addresses other limitations: the EASE is a BSD-specific gold-standard measure, the whole-brain approach avoids *a priori* region selection, and studying CHR, with sensitivity analyses adjusting for medication use and comorbidities, mitigates illness- and treatment-related confounds. Resting-state connectivity, largely driven by stable individual features^38^, is well suited to capturing trait-like BSD indexed by lifetime EASE scores. The DMN has been most consistently implicated in schizophrenia-spectrum studies^30–32,35^ and, alongside the CEN, in theoretical accounts of BSD^6,39,40^, whereas CHR findings remain heterogeneous^26,27,29^. Given this mixed evidence, we adopted an exploratory approach, broadly expecting overall BSD severity to relate to FNC across multiple networks, including the DMN. BSD-linked connections were then examined across EASE domains and compared with controls.

## Methods

### Sample

Individuals at CHR for psychosis and community controls were recruited in Melbourne, Australia, through the PREdiction SCIENTific Global Consortium (PRESCIENT) network of the Accelerating Medicines Partnership Schizophrenia (AMP-SCZ) study^41^. CHR participants were co-enrolled in the Self, Neuroscience and Psychosis (SNAP) study^25^, in which BSD was assessed with the EASE^24^. Resting-state fMRI data^42^ for both groups were obtained from AMP-SCZ (release 4.0).

Both studies enrolled individuals aged 12–30 years and excluded those with a current or past psychotic disorder, intellectual disability, neurological disorder, or significant brain injury^25,41^. AMP-SCZ also excluded individuals with more than minimal lifetime antipsychotic exposure (>50 mg haloperidol equivalent) or current antipsychotic medication use/treatment^41^. CHR status was established with the Comprehensive Assessment of At-Risk Mental States (CAARMS) in SNAP^25^ and the Positive SYmptoms and Diagnostic Criteria for the CAARMS Harmonized with the SIPS (PSYCHS) in AMP-SCZ^41^. CHR criteria comprised attenuated psychotic symptoms, brief limited intermittent psychotic symptoms, or trait vulnerability (family history of psychosis or schizotypal personality disorder) with functional decline or persistently low functioning; AMP-SCZ also accepted the equivalent SIPS-defined syndromes^25,41^. Controls did not meet CHR criteria, had no current or past Cluster A personality disorder or first-degree family history of psychotic disorders, and were not taking psychotropic medication^41^.

The final sample comprised 113 CHR participants and 80 community controls. CHR participants had valid baseline EASE data and complete, quality control (QC)-approved resting-state fMRI data from the AMP-SCZ session (baseline or 2-month follow-up) closest in time to their EASE assessment. All controls were recruited from the Melbourne community and had complete resting-state fMRI data that passed QC. The respective study protocols provide further details on recruitment, eligibility, clinical assessments, and MRI acquisition^25,41,42^.

### BSD Severity with EASE

BSD severity was assessed using the gold-standard measure in the field, the EASE^24^. EASE is a semi-structured phenomenological interview, typically completed over 90–120 minutes. The interviews were conducted by trained researchers who participated in fortnightly group supervision sessions, during which selected interview recordings and ratings were reviewed by BN and ARR. The EASE yields a total score and scores for five experiential domains: *Cognition and Stream of Consciousness*, *Self-Awareness and Presence*, *Bodily Experiences*, *Demarcation/Transitivism*, and *Existential Reorientation*. These domains assess, respectively, prereflective disturbances of cognition and stream of consciousness; the sense of self-presence and immersion in the world; the experience of psychophysical unity and embodiment; boundaries between self and others/world; and fundamental changes in metaphysical worldview, values, or interests.

The EASE has good psychometric properties. In first-episode psychosis, inter-rater agreement was high (ρ > 0.80 for total scores; mean domain-level κ = 0.65, range 0.51–0.73), and internal consistency was good to excellent (Cronbach’s α > 0.87)^43^. Total scores were also higher in schizophrenia-spectrum disorders than in other mental disorders^10,44^. Over 5 years, EASE levels remained stable in schizophrenia-spectrum disorders^13^. In CHR individuals, inter-rater agreement for EASE total scores was high (ρ = 0.78), scores were markedly elevated relative to healthy controls, and baseline scores predicted transition to psychosis^19^. Across CHR and first-episode psychosis participants, EASE scores correlated strongly with a self-report measure of anomalous self-experience (r = 0.91)^45^.

The present analyses used lifetime EASE ratings collected at the baseline SNAP assessment. Each item was rated as absent (0) or present (1) at any point in the participant’s lifetime up to that assessment, based on the participant’s responses and the interviewer’s clinical judgment. Lifetime ratings were chosen because they index the enduring propensity to BSD rather than its presence at the time of assessment. They are also less sensitive to fluctuations in BSD across the interval between EASE assessment and fMRI acquisition, which was variable and often quite extended (median = 140 days, range = 0–826 days; Table 1). To account for missing items, total and domain EASE scores were prorated (equivalent to person-mean imputation), calculated as the mean of valid item scores multiplied by the total number of items in the full scale (57 items) or domain. Higher scores indicate greater BSD severity.

**Table 1:**
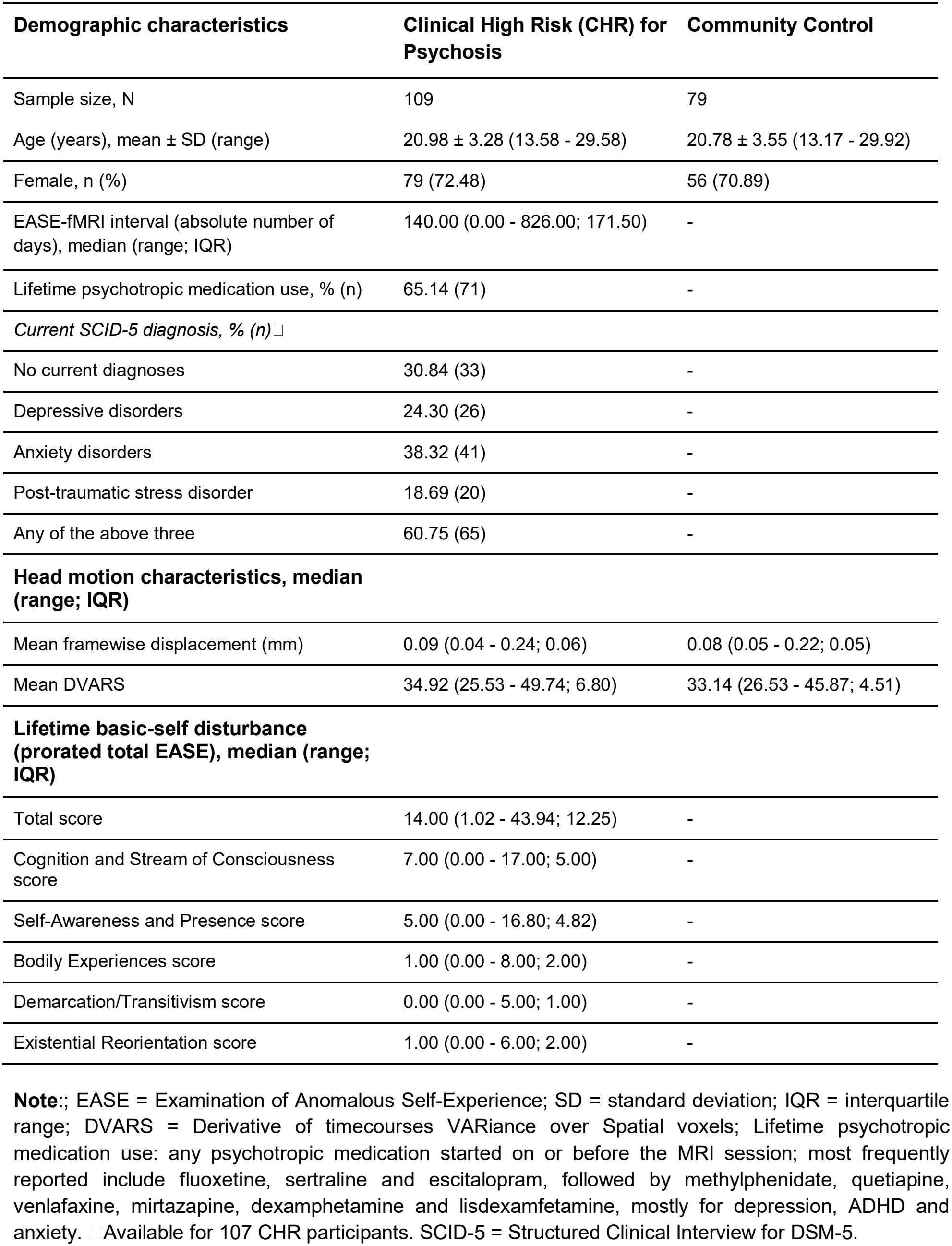
Demographic, head motion, and EASE characteristics of the analytic sample.

### Psychotropic Medication and Psychiatric Comorbidity

Sensitivity analyses adjusted for lifetime psychotropic medication use and the most prevalent current psychiatric diagnoses. Lifetime psychotropic medication use was coded as a binary variable indicating whether the participant’s SNAP medication history included any psychotropic medication initiated on or before the MRI session. Medications were classified as psychotropic based on their recorded category or mental health indication (e.g., depression, anxiety, or ADHD). Melatonin, beta-blockers, testosterone, ibuprofen, and antacids were excluded.

Current depressive, anxiety, and post-traumatic stress disorders were assessed at the baseline EASE visit using the Structured Clinical Interview for DSM-5 (SCID-5). Each diagnosis was coded as a binary variable. Together, these diagnoses accounted for 65 of the 74 participants with any current diagnosis. Diagnoses that overlap conceptually with BSD (e.g., schizotypal and borderline personality disorders) were excluded from adjustment to retain variance relevant to BSD. Less prevalent diagnoses were excluded to preserve degrees of freedom.

### Resting-State fMRI

#### Acquisition

All resting-state fMRI data were acquired at the Melbourne PRESCIENT site on 3 T Siemens Prisma scanners, using a multiband gradient-echo echo-planar imaging (EPI) sequence. Every participant was scanned on a single scanner and software version. However, across the sample, two scanners and two software versions were used (syngo MR VE11 and, following a mid-study upgrade, syngo MR XA30). For each CHR participant, the valid fMRI session closest in time to the baseline EASE assessment was selected. During scanning, participants rested with their eyes open while viewing a fixation cross.

Four 5-min runs were acquired (333 volumes per run) in an fMRI session: two with anterior-to-posterior (A–P) and two with posterior-to-anterior (P–A) phase encoding. Functional images were acquired with 2.4-mm isotropic voxels, TR = 900 ms, TE = 35 ms, and a multiband acceleration factor of 6. T1-weighted anatomical images were acquired with 0.8-mm isotropic voxels, TR = 2500 ms, TE = 2.07 ms, and a GRAPPA acceleration factor of 2. Further acquisition details are provided by Harms et al.^42^.

#### Preprocessing

MRI data were converted to BIDS format (v1.9.0) and preprocessed using fMRIPrep version 25.1.1^46^. Preprocessing included anatomical correction and segmentation, susceptibility-distortion correction, slice-timing correction, motion correction, co-registration to the T1-weighted image, and normalisation to MNI152NLin2009cAsym space. Additional MRI preprocessing details are provided in <u>Supplementary Section S1</u>.

The preprocessed resting-state fMRI data were spatially smoothed using a 6-mm full-width at half-maximum Gaussian kernel. Volumes with relative framewise displacement (FD) > 0.25 mm were identified for motion censoring^47,48^. Participants were excluded from the fMRI analyses if any volume exceeded 5 mm framewise displacement (FD), mean FD across the four runs exceeded 0.5 mm, or more than 50% of all volumes across the four runs were censored^49^. Denoising of the retained data was performed during and after ICA, as described below.

#### Spatially-Constrained Independent Component Analysis (sc-ICA)

Each 5-minute resting-state fMRI run was independently decomposed into canonical large-scale intrinsic functional networks using spatially constrained independent component analysis (sc-ICA). This semi-blind, data-driven method incorporates spatial reference templates within a multivariate objective optimization framework that maximizes spatial independence among independent components (ICs) while minimizing their deviation from the templates. Unlike traditional group ICA, this approach can be applied reliably to individual 5-minute runs, capturing participant- and run-specific spatiotemporal variability while preserving functional network correspondence across runs, participants and datasets^50^. Decomposing each run separately allowed the IC maps to accommodate run-specific differences in head position, spatial registration, arousal, and motion, while the shared templates ensured that ICs from different runs represented the same canonical networks. The approach also circumvents the need for manual classification of ICs as signal or noise^50,51^.

Here, sc-ICA was implemented using multivariate objective optimization ICA with reference (MOO-ICAR)^51^ in the GIFT software toolbox (v4.0.6.0; https://trendscenter.org/software/gift/). The reference templates were derived from a group-level spatial ICA model previously developed and cross-validated across independent resting-state fMRI datasets comprising 100,000+ participants^50^. The lowest-order model in Iraji et al.^50^ yielded 25 ICs, of which 11 were identified as meaningful large-scale functional networks following the exclusion of noise-related ICs. These 11 previously selected ICs were adopted as reference templates in the present analysis, thereby implicitly limiting the contribution of noise-related ICs.

The 11 canonical functional networks and their principal anatomical regions (**Figure 1**) in the template order were: (1) **limbic network**, encompassing the amygdala, hippocampus, temporal pole, temporoparietal regions, and ventral anterior insula; (2) **anterior DMN**, comprising primarily the medial and ventral prefrontal cortex and frontal pole, with some portions of the PCC; (3) **subcortical network**, encompassing the putamen, thalamus, caudate, nucleus accumbens, and globus pallidus; (4) **dorsal attention–left CEN**, comprising the left ventrolateral, rostrolateral, and dorsolateral prefrontal cortex (DLPFC), intraparietal sulcus (IPS), superior parietal lobule (SPL), medial superior prefrontal cortex, and dorsal anterior insula; (5) **cerebellar network**; (6) **posterior DMN**, encompassing the PCC, precuneus, and retrosplenial cortex; (7) **visual–dorsal attention network**, comprising central extrastriate visual, temporo-occipital, superior parietal, and parieto-occipital regions; (8) **right CEN**, encompassing the right ventrolateral prefrontal cortex and DLPFC, inferior parietal lobule (IPL), IPS, and medial superior prefrontal cortex; (9) **somatomotor network**, comprising somatomotor, postcentral, and medial frontal regions; (10) **visual network**, encompassing central and peripheral striate and extrastriate visual regions; and (11) **somatomotor–ventral attention network**, comprising central and secondary somatomotor regions and the postcentral gyrus.

**Figure 1:**
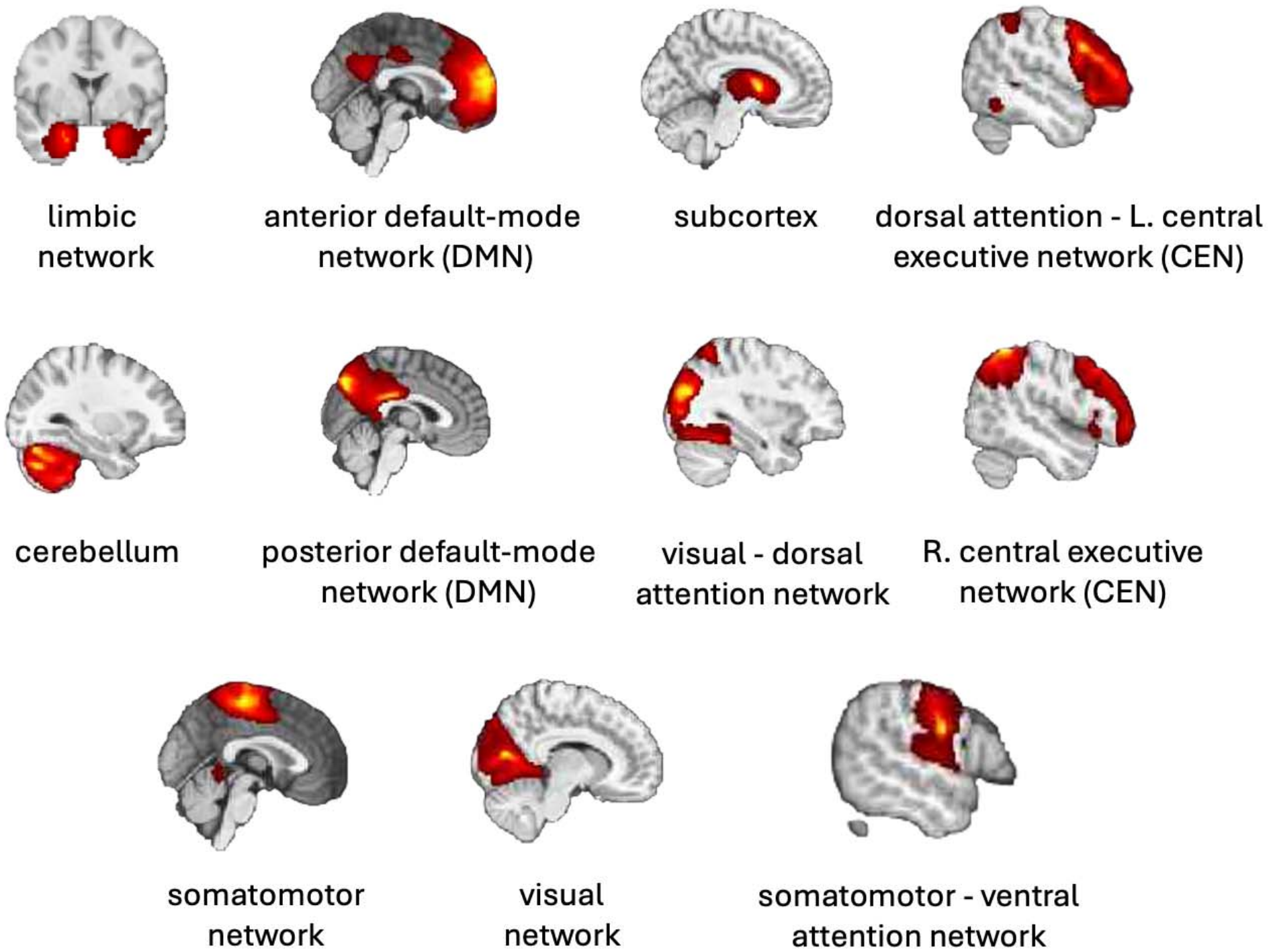
Spatial maps of the 11 canonical large-scale intrinsic functional networks used as spatial templates for spatially constrained independent component analysis (sc-ICA). Templates were derived from a previously validated group-level ICA model^50^. Cortical networks were labelled according to their spatial correspondence with the Yeo 7-network parcellation^52^. Maps are displayed on selected slices of MNI anatomical template brain. L., left; R., right.

Each preprocessed and smoothed resting-state run (333 volumes) was decomposed into these 11 canonical functional networks (ICs) and their corresponding time courses. ICA was constrained to an analysis mask generated by averaging the standard-space brain masks across all CHR participants and runs, thresholding the resulting mean mask at 0.8, and multiplying it by the standard MNI brain template. Each run’s IC time courses were converted to z-scores, low-pass filtered at 0.15 Hz, detrended to remove linear, quadratic, and cubic trends, and denoised using a regression model comprising 12 motion parameters (six rigid-body estimates and their temporal derivatives) and spike regressors representing non-steady-state and motion-censored volumes (FD > 0.25 mm). Spatial correspondence between the run-level IC maps of each participant and their reference templates is reported in Supplementary Table 1, with representative examples shown in Supplementary Figure 1.

Each cortical IC was labelled based on the spatial correspondence of its respective reference template with the canonical Yeo 7-network parcellation^52^ using the Network Correspondence Toolbox (NCT)^53^. In NCT, spatial correspondence was quantified using Dice coefficients, with statistical significance assessed using spin-test permutations. The labelled IC networks are shown in **Figure 1**, and their corresponding Dice coefficients and spin-test results are reported in Supplementary Table 2 and visualised in Supplementary Figure 2.

#### FNC calculation

FNC among the 11 denoised ICs was estimated using pairwise Pearson correlations, yielding 55 unique network connections. For each participant, FNC was computed from the full IC time series obtained by concatenating all four separately post-processed 5-min runs, totalling 20 minutes (1,332 timepoints) of fMRI data. Concatenation was performed to enhance the reliability of connectivity estimates by increasing the total fMRI scan duration and number of analyzed BOLD timepoints^54^. The resulting correlation coefficients were Fisher z-transformed.

### Association Between lifetime BSD Severity and FNC

Within the CHR sample, FNC values were first residualized for mean FD, mean Derivative of timecourses VARiance over Spatial voxels (DVARS), scanner identity, and scanner software version. Partial Spearman correlations were computed between lifetime total EASE scores and residualized FNC values, controlling for age, sex, and the absolute interval between EASE assessment and fMRI scan. Family-wise error (FWE) across all the 55 associations was controlled using non-parametric Freedman–Lane permutation testing (100,000 permutations) with the maximum-statistic approach^55^. Each permutation applied the same shuffling of participants to all connections and retained the largest absolute statistic to form the null distribution. Significance was defined as FWE-corrected *p* < 0.05, and two-tailed 95% confidence intervals were estimated from 10,000 bootstrap resamples.

Exploratory domain-level tests were restricted to FNC connections associated with total EASE scores at uncorrected analytical p < 0.05, including those surviving FWE correction. As scores in the *Cognition and Stream of Consciousness* and *Self-Awareness and Presence* domains were predominantly nonzero and continuously distributed, these domains were examined using the same partial Spearman correlation approach, with FDR correction applied across the eight resulting correlations (four connections × two domains).

The *Bodily Experiences*, *Demarcation/Transitivism*, and *Existential Reorientation* domains exhibited a high proportion of zero scores and were therefore examined separately using presence–absence comparisons (score > 0 vs. score = 0). For the same selected connections, Welch-type analysis of covariance (ANCOVA), which allows unequal residual variances between groups, compared residualized FNC values between CHR participants with zero and nonzero domain scores, controlling for age, sex and the EASE–fMRI interval. FDR correction was applied across these 12 ANCOVAs (four connections × three domains).

Sensitivity analyses reassessed the total and domain-level associations after additionally adjusting for lifetime psychotropic medication use and current comorbid depressive, anxiety and post-traumatic stress disorders, given their potential influence on FNC and its associations with EASE scores. These analyses included the 107 CHR participants with valid SCID-5 data.

### Group differences in EASE-related FNCs between CHR and control participants

FNCs significantly associated with total EASE scores or any EASE domain after correction for multiple comparisons were compared between the analysed CHR sample and the held-out control sample using Welch-type ANCOVA, controlling for mean FD, mean DVARS, scanner identity, scanner software version, age, and sex. FNCs showing significant between-group differences were reassessed in sensitivity analyses additionally controlling for lifetime psychotropic medication use and current comorbidity.

## Results

### Sample characteristics

Following post-fMRIPrep quality control, three CHR participants and one control participant were excluded for excessive head motion (maximum FD > 5 mm, mean FD > 0.5 mm, or >50% of volumes with FD > 0.25 mm), and one additional CHR participant was excluded for erroneous fMRIprep BOLD-to-anatomical registration. The final analytic sample comprised 109 CHR participants (age: mean ± SD = 21 ± 3.3 years, range = 14–30 years; 72.5% female) and 79 control participants (age: mean ± SD = 21 ± 3.5 years, range = 13–30 years; 70.9% female). Age and sex did not differ significantly (p > 0.05) between the CHR and control groups (Table 1). Mean DVARS was significantly higher in the CHR group than in the control group (Mann–Whitney U test; rank-biserial r = 0.21, p = 0.017), whereas mean FD showed a nonsignificant difference in the same direction (rank-biserial r = 0.17, p = 0.052). Both were controlled for in all analyses.

Scores in the *Cognition and Stream of Consciousness* and *Self-Awareness and Presence* EASE domains were predominantly nonzero (98%) and continuously distributed. In contrast, the remaining three domains showed substantial proportions of zero scores: *Bodily Experiences* (44%), *Demarcation/Transitivism* (52%), and *Existential Reorientation* (50%). The nonzero scores in these domains were also limited to a few discrete severity levels. Demographic, head motion, and EASE characteristics are summarized in Table 1.

### FNC correlates of lifetime BSD severity

Four network pairs were associated with total EASE scores at the uncorrected threshold, and one of these survived FWE correction (**Figure 2a**). All analyses were adjusted for age, sex, the EASE–fMRI interval, head motion, scanner identity and scanner software version. Higher total EASE scores were associated with weaker negative visual–right CEN connectivity (ρ = 0.34, 95% CI [0.15, 0.51], FWE-corrected p = 0.019; **Figure 2b**).

**Figure 2:**
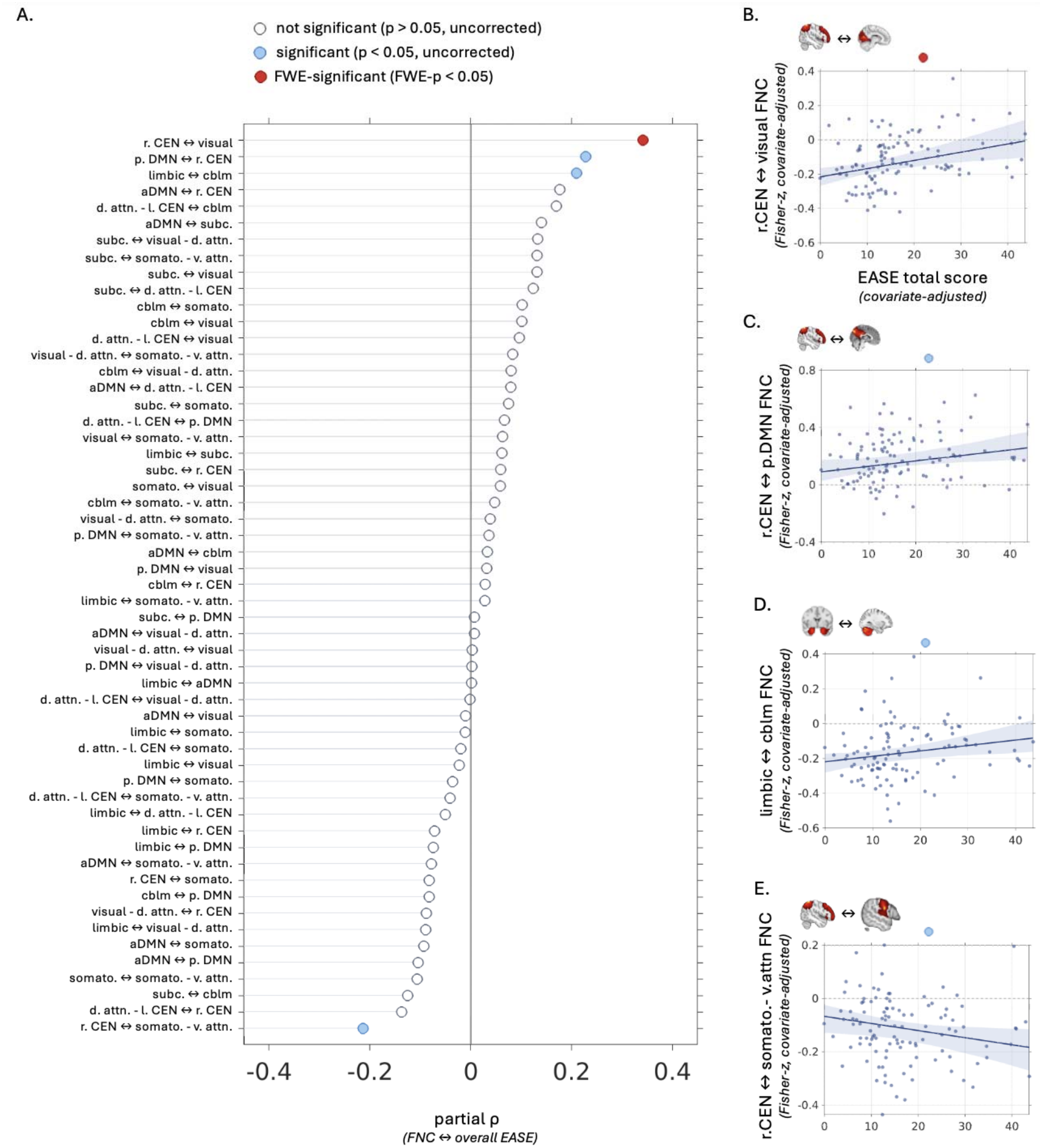
Associations between lifetime BSD severity and functional network connectivity (FNC) in CHR participants (n = 109). (**A**) Partial Spearman correlations (ρ) between total EASE scores and all 55 FNC pairs, ordered from most positive to most negative. Red markers indicate associations surviving FWE correction (FWE-corrected p < 0.05; 100,000 permutations), blue markers indicate associations significant only at the uncorrected threshold (p < 0.05), and white markers indicate non-significant associations. (**B–E**) Covariate-adjusted FNC plotted against covariate-adjusted prorated total EASE scores for (**B**) visual–right CEN, (**C**) posterior DMN–right CEN, (**D**) limbic–cerebellar and (**E**) somatomotor-ventral attention–right CEN connectivity. Brain insets show the two networks in each pair, and the marker above each panel indicates significance as in (A). Lines show Theil–Sen fits with shaded 95% confidence intervals, and dashed lines mark zero connectivity. All analyses were adjusted for age, sex, EASE–fMRI interval, mean framewise displacement (FD), mean DVARS, scanner identity and scanner software version. Abbreviations: aDMN, anterior DMN; cblm, cerebellar network; CEN, central executive network; d. attn., dorsal attention; DMN, default mode network; EASE, Examination of Anomalous Self-Experience; FWE, family-wise error; l., left; p., posterior; r., right; somato., somatomotor; subc., subcortical network; v. attn., ventral attention.

The remaining three associations reached significance only at the uncorrected threshold. Higher total EASE scores were associated with stronger positive posterior DMN–right CEN connectivity (ρ = 0.21, 95% CI [0.02, 0.39], p = 0.031; **Figure 2c**), weaker negative limbic–cerebellar connectivity (ρ = 0.23, 95% CI [0.06, 0.39], p = 0.019; **Figure 2d**) and stronger negative somatomotor-ventral attention–right CEN connectivity (ρ = −0.21, 95% CI [−0.38, −0.03], p = 0.028; **Figure 2e**).

In sensitivity analyses (n = 107) additionally adjusting for lifetime psychotropic medication use and current comorbidity, all four associations remained significant at their original thresholds: visual–right CEN (ρ = 0.34, 95% CI [0.15, 0.51], FWE-corrected p = 0.029), posterior DMN–right CEN (ρ = 0.23, 95% CI [0.02, 0.42], p = 0.020), limbic–cerebellar (ρ = 0.25, 95% CI [0.07, 0.41], p = 0.012) and somatomotor-ventral attention–right CEN (ρ = −0.23, 95% CI [−0.40, −0.03], p = 0.021).

### Domain-level EASE-FNC associations

Exploratory analyses of the four FNC pairs identified in the total EASE analysis yielded three domain-level correlations that survived FDR correction (**Figure 3a**). Higher scores in both *Self-Awareness and Presence* (ρ = 0.28, 95% CI [0.10, 0.45], FDR-corrected p = 0.015; **Figure 3b**) and *Cognition and Stream of Consciousness* (ρ = 0.31, 95% CI [0.11, 0.48], FDR-corrected p = 0.011; **Figure 3c**) were associated with weaker negative visual–right CEN connectivity. Higher *Cognition and Stream of Consciousness* scores were also associated with weaker negative limbic–cerebellar connectivity (ρ = 0.24, 95% CI [0.07, 0.41], FDR-corrected p = 0.031; **Figure 3d**). At the uncorrected threshold only, higher *Cognition and Stream of Consciousness* scores were associated with stronger negative somatomotor-ventral attention–right CEN connectivity (ρ = −0.21, 95% CI [−0.38, −0.02], p = 0.034).

**Figure 3.**
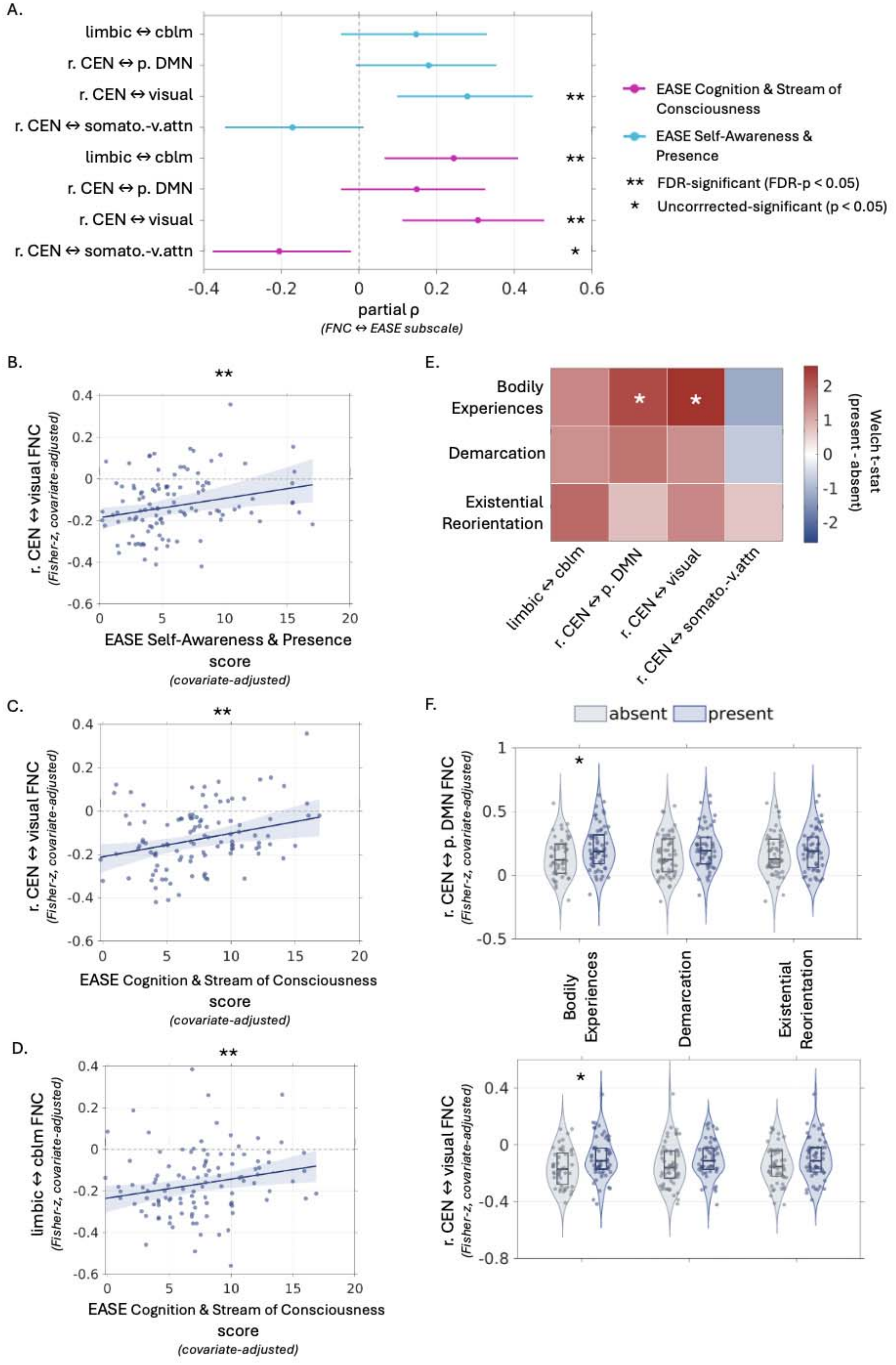
Associations between domain-level lifetime BSD and functional network connectivity (FNC) in CHR participants (n = 109). (**A**) Partial Spearman correlations (ρ, with 95% bootstrap confidence intervals) between the four FNC pairs identified in the total EASE analysis and Cognition and Stream of Consciousness (magenta) or Self-Awareness and Presence (light blue) scores. (**B–D**) Covariate-adjusted FNC plotted against covariate-adjusted domain scores for visual–right CEN connectivity with (**B**) Self-Awareness and Presence and (**C**) Cognition and Stream of Consciousness, and (**D**) limbic–cerebellar connectivity with Cognition and Stream of Consciousness. Lines show Theil–Sen fits with shaded 95% confidence intervals, and dashed lines in (A–D) mark zero. (**E**) Heatmap of Welch-type ANCOVA t-statistics (present minus absent) comparing the four FNC pairs between participants with and without Bodily Experiences, Demarcation/Transitivism and Existential Reorientation disturbances. (**F**) Violin plots, with embedded box plots and individual participants, of posterior DMN–right CEN (top) and visual–right CEN (bottom) connectivity in participants with absent versus present disturbances in each of these three domains. Only Bodily Experiences showed differences reaching uncorrected significance (absent n = 48, present n = 61). All analyses were adjusted for age, sex, EASE–fMRI interval, mean FD, mean DVARS, scanner identity and scanner software version. **FDR-corrected p < 0.05; *uncorrected p < 0.05. Network labels follow Figure 2. Abbreviations: cblm, cerebellar network; CEN, central executive network; DMN, default mode network; EASE, Examination of Anomalous Self-Experience; FDR, false discovery rate; p., posterior; r., right; somato., somatomotor; v. attn., ventral attention.

None of the presence–absence comparisons for the remaining three EASE domains survived FDR correction (**Figure 3e**). At the uncorrected threshold, participants endorsing *Bodily Experiences* disturbances (n = 61) showed weaker negative visual–right CEN connectivity (t(101.4) = 2.59, Cohen’s d = 0.50, p = 0.011) and stronger positive posterior DMN–right CEN connectivity (t(100.9) = 2.24, Cohen’s d = 0.44, p = 0.027) than those reporting no such disturbances (n = 48) (**Figure 3f**). No comparisons for *Demarcation/Transitivism* or *Existential Reorientation* reached uncorrected significance.

In sensitivity analyses (n = 107) additionally adjusting for lifetime psychotropic medication use and current comorbidity, all three FDR-significant correlations remained significant: visual–right CEN connectivity with *Self-Awareness and Presence* (ρ = 0.29, 95% CI [0.11, 0.47], FDR-corrected p = 0.015) and with *Cognition and Stream of Consciousness* (ρ = 0.29, 95% CI [0.08, 0.47], FDR-corrected p = 0.015), and limbic–cerebellar connectivity with *Cognition and Stream of Consciousness* (ρ = 0.26, 95% CI [0.07, 0.43], FDR-corrected p = 0.026). Among the associations significant only at the uncorrected threshold, the *Bodily Experiences* difference in visual–right CEN connectivity remained significant (t(94.5) = 2.38, Cohen’s d = 0.49, p = 0.019), whereas somatomotor-ventral attention–right CEN connectivity with *Cognition and Stream of Consciousness* (ρ = −0.20, 95% CI [−0.37, 0.01], p = 0.050) and the *Bodily Experiences* difference in posterior DMN–right CEN connectivity (t(95.0) = 1.89, Cohen’s d = 0.39, p = 0.062) narrowly missed this threshold, with effect sizes similar to the primary analysis.

### CHR-control comparisons of EASE-related FNCs

Two unique connections survived correction for multiple comparisons in the total or domain-level EASE analyses: limbic–cerebellar and visual–right CEN connectivity. Of these, only limbic–cerebellar connectivity differed significantly between groups, being less negative in CHR participants than in controls (t(162.5) = 2.26, Cohen’s d = 0.37, p = 0.025; **Figure 4**). The difference remained significant after additionally adjusting for lifetime psychotropic medication use and current comorbidity (107 CHR vs 79 controls; t(165.1) = 2.34, Cohen’s d = 0.54, p = 0.020). The persistence of the group difference after adjustment suggests that lifetime psychotropic medication use and current comorbidity, as measured here, are unlikely to explain the weaker limbic–cerebellar anticorrelation in CHR participants.

**Figure 4.**
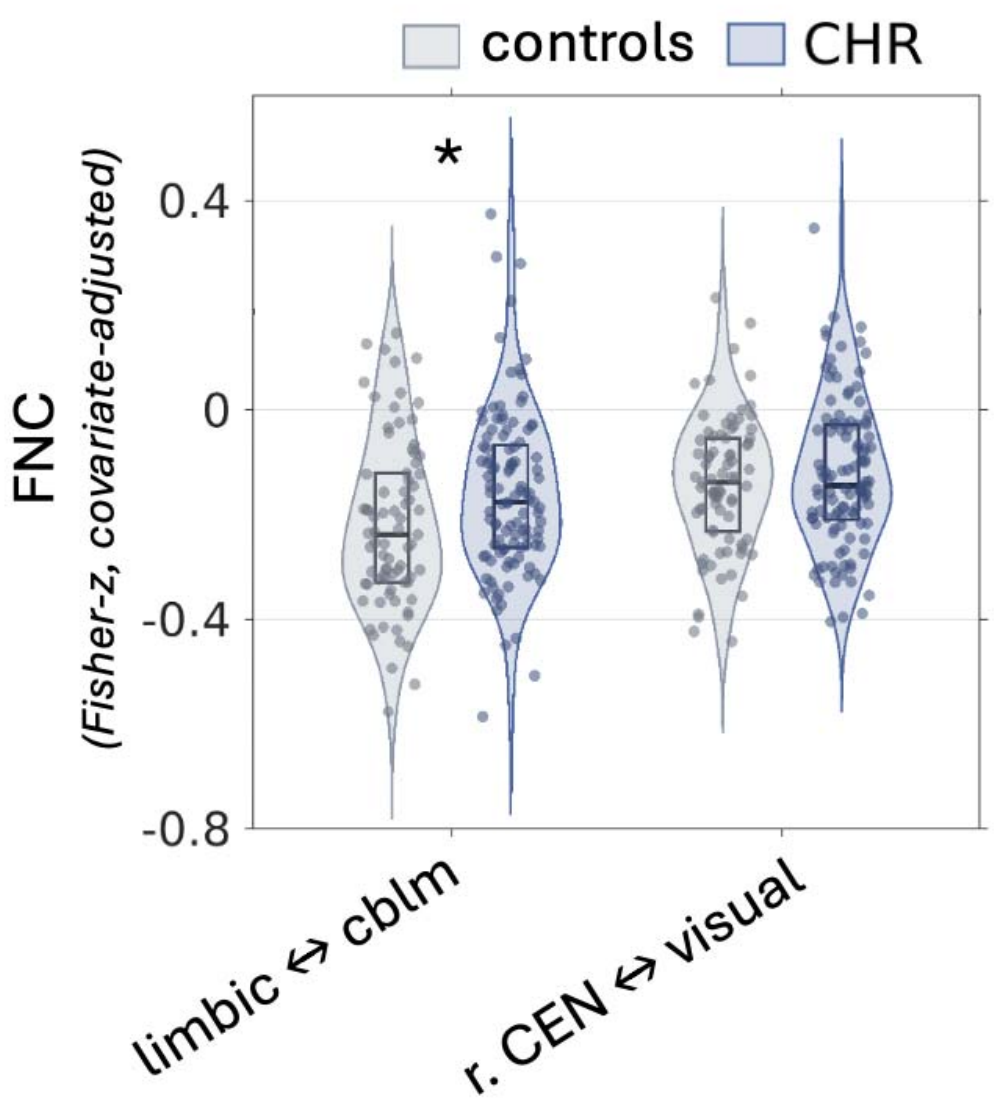
Comparison of BSD-associated functional network connectivity (FNC) between CHR participants and community controls. Violin plots show limbic–cerebellar and visual–right CEN connectivity in controls (n = 79) and CHR participants (n = 109). Only limbic–cerebellar connectivity differed significantly between groups. Group comparisons were adjusted for age, sex, mean FD, mean DVARS, scanner identity, and scanner software version. *p < 0.05. Abbreviations: cblm, cerebellar network; CEN, central executive network; FNC, functional network connectivity; r., right.

Visual–right CEN connectivity did not differ significantly between groups (t(172.0) = 0.80, Cohen’s d = 0.13, p = 0.422), although the direction of the small difference aligned with that of its EASE association.

## Discussion

In the largest CHR fMRI study of BSD to date, weaker visual–right CEN anticorrelation was the only connection among all those tested whose association with overall lifetime BSD severity survived FWE correction. In exploratory FDR-corrected analyses, this connection also tracked two EASE domains: *Cognition and Stream of Consciousness*, and *Self-Awareness and Presence*. Visual–executive connectivity thus emerged as the most robust correlate of BSD as a whole. *Cognition and Stream of Consciousness* disturbances were also associated with weaker limbic–cerebellar anticorrelation; this anticorrelation was also weaker in CHR vs. controls. These effects survived adjustment for lifetime psychotropic medication use and current comorbid diagnoses. The DMN was less robustly implicated than expected: stronger posterior DMN–right CEN coupling accompanied greater total BSD and *Bodily Experiences* disturbances, but only at uncorrected thresholds. As lifetime BSD ratings and resting-state connectivity both index relatively stable individual characteristics^12–15,38^, the significant associations more plausibly reflect enduring tendencies toward BSD than experiences during scanning. Whether these patterns predispose individuals to BSD, develop through its recurrence, or both remains unknown.

Weaker visual–right CEN anticorrelation suggests reduced differentiation between perceptual and executive systems, which may leave the attentional processes that normally organize visual experience of the world more susceptible to disruption. Visual–right lateral prefrontal interactions help prioritize goal-relevant sensory features and support their entry into working memory^56,57^. In schizophrenia, diminished separation between sensory and frontoparietal systems has been linked to inefficient integration of bottom-up sensory input with executive control^58^. A related loss of sensory–executive differentiation may thus emerge during the CHR phase, tracking BSD severity. The BSD literature describes a reciprocal process: unfamiliar or poorly integrated perceptions capture attention, and sustained attention may amplify isolated details while weakening their contextual integration^59^. The implicated EASE domains include corresponding phenomena, such as perceptual details holding attention without their usual hierarchy of relevance and compulsive analysis of one’s surroundings^24^. Experience may thereby be repeatedly drawn away from immediate, prereflective, embodied engagement toward observation, loosening cognitive–perceptual grip on conventional reality and disturbing the interplay between experience as lived and as perceived. This process accords with hyperreflexivity and perceptual disintegration as contributing features of BSD^4–6,60^, and may also contribute to linked dissociative experiences, such as derealization and depersonalization^5^. Notably, the connection was most robustly associated with total lifetime BSD, which may capture a single latent disturbance, as suggested by the EASE’s monofactorial structure^61^. Its associations with both the cognitive and self-presence domains are consistent with this broad relevance. Given the attentional role of visual–executive interactions, the visual-CEN connection may most directly reflect an enduring, trait-like propensity toward hyperreflexivity.

In CHR samples more broadly, visual disturbances and altered perceptual processing have been linked to changes in connectivity between visual and frontal or association regions, both at rest^62–64^ and during tasks^65^. In our study, CHR participants showed numerically, but not significantly, weaker visual–right CEN anticorrelation than controls, possibly because BSD was mild in most participants (median total EASE score = 14). Visual–executive alterations could become more distinguishable from controls at higher BSD severity or with perceptually anchored or task-based paradigms.

Weaker limbic–cerebellar anticorrelation may reflect a vulnerability in the coordination between the generation of thought and its implicit anticipation, rendering the continuity and familiarity of thinking more fragile. Within the limbic network, the hippocampus and wider medial temporal lobe are thought to support the generation of spontaneous thought^66^, and hippocampal dysfunction is a leading candidate mechanism for psychosis onset^67,68^. The cerebellum is proposed to acquire and hold internal models of mental representations, allowing thought, like movement, to unfold predictively and implicitly^69^. Accordingly, cerebellar degeneration compromises continuous mental transformations^70^, and disrupted cerebellar prediction has been implicated in psychosis^71^. The cerebellum also contributes to emotion processing^72^ and, through polysynaptic routes to the amygdala and hippocampus, likely supports emotional memory^73,74^. Weaker opposition between these systems may therefore leave spontaneously arising thoughts less anticipated and less integrated with their affective context. Thoughts lacking their expected embodied emotional resonance can feel distant, alien, or not self-generated^59^. This may explain the specific association with *Cognition and Stream of Consciousness* disturbances, which include phenomena such as thought interference, thought pressure, and loss of thought ipseity^24^.

Unlike visual–executive connectivity, limbic–cerebellar anticorrelation additionally distinguished CHR participants, including those without medication use or comorbid diagnoses, from controls. Although limbic–cerebellar connectivity remains largely unexamined in CHR samples, cerebello-thalamo-cortical hyperconnectivity has been found to predict transition to psychosis and to correlate with disorganization symptoms in CHR individuals^75^. Limbic–cerebellar alterations have also been reported in first-episode schizophrenia^76^, including in drug-naïve patients^77^, and in depression^78^. Such alterations may therefore already be present during the CHR phase, possibly reflecting a broader, partly transdiagnostic vulnerability of which a disturbed stream of consciousness is one experiential expression.

Although no DMN connection survived correction for multiple comparisons, at the uncorrected threshold, stronger positive posterior DMN–right CEN coupling was linked to greater total BSD and *Bodily Experiences* disturbances. This parallels the reduction of medial prefrontal–right dorsolateral prefrontal anticorrelation in at-risk individuals, which accompanied body perception disturbances and was interpreted as a blurring of internally and externally focused states^29^. BSD accounts similarly propose that increased DMN–CEN coupling blurs self–world differentiation^6,39,40^, and such coupling may lower the threshold at which the normally tacit bodily self^79^ becomes an object of executive scrutiny and heightened awareness. Posterior DMN involvement in our study is also consistent with its role in first-person and bodily self-experience^32,80–82^. Prior DMN findings were largely regional, task-based, or restricted to *a priori* DMN regions^28,29,31,32,35^, whereas our large-scale networks, with whole-brain correction, may dilute circumscribed regional effects. Posterior DMN–CEN coupling may therefore contribute to specific experiences, such as bodily disturbances, within a broader multi-network pattern of BSD.

This study has several limitations. Its cross-sectional design precludes inferences about causality or prognosis. The smaller control group may have limited power to detect subtle group differences. The interval between the EASE and fMRI scan was long for some participants. Using lifetime ratings and adjusting for the interval partly mitigated this, but BSD emerging or changing after the EASE assessment could not be captured. Lifetime ratings also rely on retrospective reporting and do not distinguish past from current experiences. Conversely, a single resting-state scan captures connectivity at one time point, including state-dependent variation such as arousal or mood^38^, which may attenuate associations with lifetime BSD. Scans were acquired with eyes open during fixation; generalization to eyes-closed conditions would suggest that the visual–executive association reflects truly intrinsic network organization rather than dependence on ongoing visual input. BSD was mild in most participants, and three EASE domains could only be reliably analyzed as present or absent, limiting sensitivity to severity-dependent effects. Because CHR status is clinically heterogeneous and group differences need not reflect BSD per se, we tested EASE–FNC associations first and compared only implicated connections with controls; CHR–control differences unrelated to BSD were therefore not examined. Domain-level analyses were restricted to connections linked to total EASE scores, so independent whole-brain correlates of individual domains remain to be characterized. Associations were also tested connection by connection; multivariate approaches could complement these findings by identifying distributed patterns spanning multiple connections.

Finally, large-scale ICA networks provided whole-brain coverage with fewer tests but precluded precise regional localization.

Clinically, neural correlates of BSD, such as visual–executive and limbic–cerebellar connectivity, could provide objective markers of vulnerability that complement lengthy phenomenological interviews. Because BSD predicts transition to psychosis and poorer recovery^18,19,22,23^, these connections may hold prognostic value for early detection and prevention, and could also guide neuromodulation and neurofeedback approaches^83^. Such applications, however, require replication and prospective validation in longitudinal studies. Contemplative neuroscience offers a complementary lens. Meditative meta-awareness, the deliberate observation of one’s own experience, has been proposed to overlap phenomenologically with hyperreflexivity^84^. Neurophenomenological comparisons of CHR participants and meditators could therefore clarify which neural features are shared, which distinguish distressing self-disturbance from tranquil self-transcendence, and how the intensity and frequency of hyperreflexive experience in BSD relate to the connectivity patterns observed in the context of meditation.

Overall, lifetime BSD severity in CHR individuals was associated with reduced segregation between large-scale networks, most robustly between the visual network and the right CEN. This weaker visual–executive opposition may reflect hyperreflexivity directed at perception, whereby perceptual experience tends to become a detached object of executive scrutiny and to lose its tacit coherence. Altered limbic–cerebellar coordination was associated with disturbances in the continuity and subjective ownership of thought, and also distinguished CHR participants from controls. Together, these findings identify initial network-level neural correlates of BSD in CHR, consistent with a disturbance in which experience, from visual perception to the stream of thought, becomes an object of observation and loses the tacit integration through which it is lived as one’s own.

## Author Contributions

**SG:** Conceptualization, Formal analysis, Visualization, Writing – original draft, Writing – review & editing. **AZ, BN:** Supervision, Writing – review & editing. **VC:** Conceptualization, Supervision, Writing – review & editing. **All other co-authors:** Writing – review & editing.

## Data Availability

AMP SCZ data is available from the NIMH Data Archive (NDA). SNAP study data is available from the researchers upon request.

