## Supplementary Material for "Resting-State Network Connectivity Correlates of Basic-Self Disturbance in Clinical High-Risk for Psychosis"

### S1. MRI preprocessing

Within fMRIPrep, T1-weighted images underwent intensity non-uniformity correction and skull stripping using Advanced Normalization Tools (ANTs; version 2.6.0) ^1^. Brain-extracted T1-weighted images were segmented into cerebrospinal fluid, white matter, and grey matter using FSL FAST ^2^ and non-linearly normalised to MNI152NLin2009cAsym standard space using ANTs. For each resting-state fMRI run, a BOLD reference image was generated. Slice-timing correction was applied to the BOLD series using the middle slice as the temporal reference. Susceptibility-induced distortions were corrected using field maps estimated with FSL TOPUP from pairs of anterior-to-posterior (A-P) and posterior-to-anterior (P-A) spin-echo EPI images acquired for each set of functional runs ^3^. The field maps were rigidly aligned to the BOLD reference image, and the distortion-corrected BOLD reference was co-registered to the T1-weighted reference using FreeSurfer’s *bbregister*, which implements boundary-based registration with six degrees of freedom ^4^. An aligned T2-weighted image was used to initialise the co-registration. Head-motion parameters relative to the BOLD reference, including transformation matrices and six rotation and translation parameters, were estimated before spatiotemporal filtering using FSL MCFLIRT ^5^. All spatial transformations were combined and applied in a single interpolation step, producing preprocessed, spatially normalised BOLD data. The data were subsequently smoothed in FSL using a Gaussian kernel with a 6-mm full width at half maximum.

### S2. Correspondence between run-specific subject ICs and reference templates

In the Supplementary Table 1 below, template and run-specific IC maps were z-scored within the analysis mask; template regions were defined at z > 1.96 and run-specific IC regions at z > 2.3, and each suprathreshold voxel was weighted by how far its z-value exceeded the threshold. Intensity-weighted spatial coverage is the proportion of the template’s weighted signal that falls within the run-specific IC’s suprathreshold region. Intensity-weighted spatial leakage is the proportion of the run-specific IC’s weighted signal that falls outside the template region. Both metrics range from 0 to 1, with higher coverage and lower leakage indicating closer correspondence, and the weighting ensures that mismatches at peak voxels count more than mismatches at the weak fringes. Correspondence was consistent across participants: mean leakage ranged from 0.05 to 0.25 and mean coverage from 0.46 to 0.74 across networks, no run exceeded a leakage of 0.51 or fell below a coverage of 0.22, and values were similar in CHR and HC participants.

**Supplementary Table 1:** Spatial correspondence between the reference template ICs and the run-specific ICs in CHR and HC participants. Networks are listed in IC order (IC1–IC11).

| **IC Network** | **spatial leakage,**  mean (min. - max.) | **spatial coverage,**  mean (min. - max.) | **spatial leakage,**  mean (min. - max.) | **spatial coverage,**  mean (min. - max.) |
| --- | --- | --- | --- | --- |
|  | **CHR** (109 participants x 4 fMRI runs) | | **HC** (79 participants x 4 fMRI runs) | |
| **limbic** | 0.17 (0.06 - 0.37) | 0.47 (0.28 - 0.72) | 0.18 (0.06 - 0.41) | 0.46 (0.22 - 0.70) |
| **a.DMN** | 0.18 (0.09 - 0.37) | 0.56 (0.41 - 0.71) | 0.18 (0.08 - 0.34) | 0.57 (0.48 - 0.72) |
| **subcortex** | 0.09 (0.02 - 0.34) | 0.62 (0.35 - 0.75) | 0.08 (0.02 - 0.20) | 0.62 (0.42 - 0.78) |
| **d.attn. - l.CEN** | 0.23 (0.10 - 0.42) | 0.49 (0.29 - 0.60) | 0.22 (0.11 - 0.42) | 0.49 (0.35 - 0.61) |
| **cerebellum** | 0.16 (0.05 - 0.44) | 0.52 (0.28 - 0.71) | 0.17 (0.06 - 0.35) | 0.51 (0.32 - 0.74) |
| **p.DMN** | 0.11 (0.03 - 0.24) | 0.60 (0.51 - 0.72) | 0.11 (0.03 - 0.23) | 0.60 (0.53 - 0.69) |
| **visual - d.attn.** | 0.19 (0.07 - 0.35) | 0.50 (0.30 - 0.63) | 0.20 (0.10 - 0.38) | 0.49 (0.36 - 0.59) |
| **r.CEN** | 0.25 (0.12 - 0.43) | 0.53 (0.34 - 0.63) | 0.25 (0.13 - 0.43) | 0.53 (0.42 - 0.63) |
| **somato.** | 0.16 (0.03 - 0.51) | 0.56 (0.31 - 0.79) | 0.17 (0.03 - 0.44) | 0.57 (0.34 - 0.74) |
| **visual** | 0.06 (0.01 - 0.18) | 0.74 (0.57 - 0.86) | 0.05 (0.01 - 0.14) | 0.74 (0.60 - 0.82) |
| **somato. - v.attn.** | 0.14 (0.03 - 0.51) | 0.63 (0.25 - 0.75) | 0.12 (0.03 - 0.45) | 0.65 (0.43 - 0.73) |

*a.DMN, anterior default mode network; CHR, clinical high risk; d.attn., dorsal attention; HC, healthy controls; IC, independent component; l.CEN, left central executive network; p.DMN, posterior default mode network; r.CEN, right central executive network; somato., somatomotor; v.attn., ventral attention.*

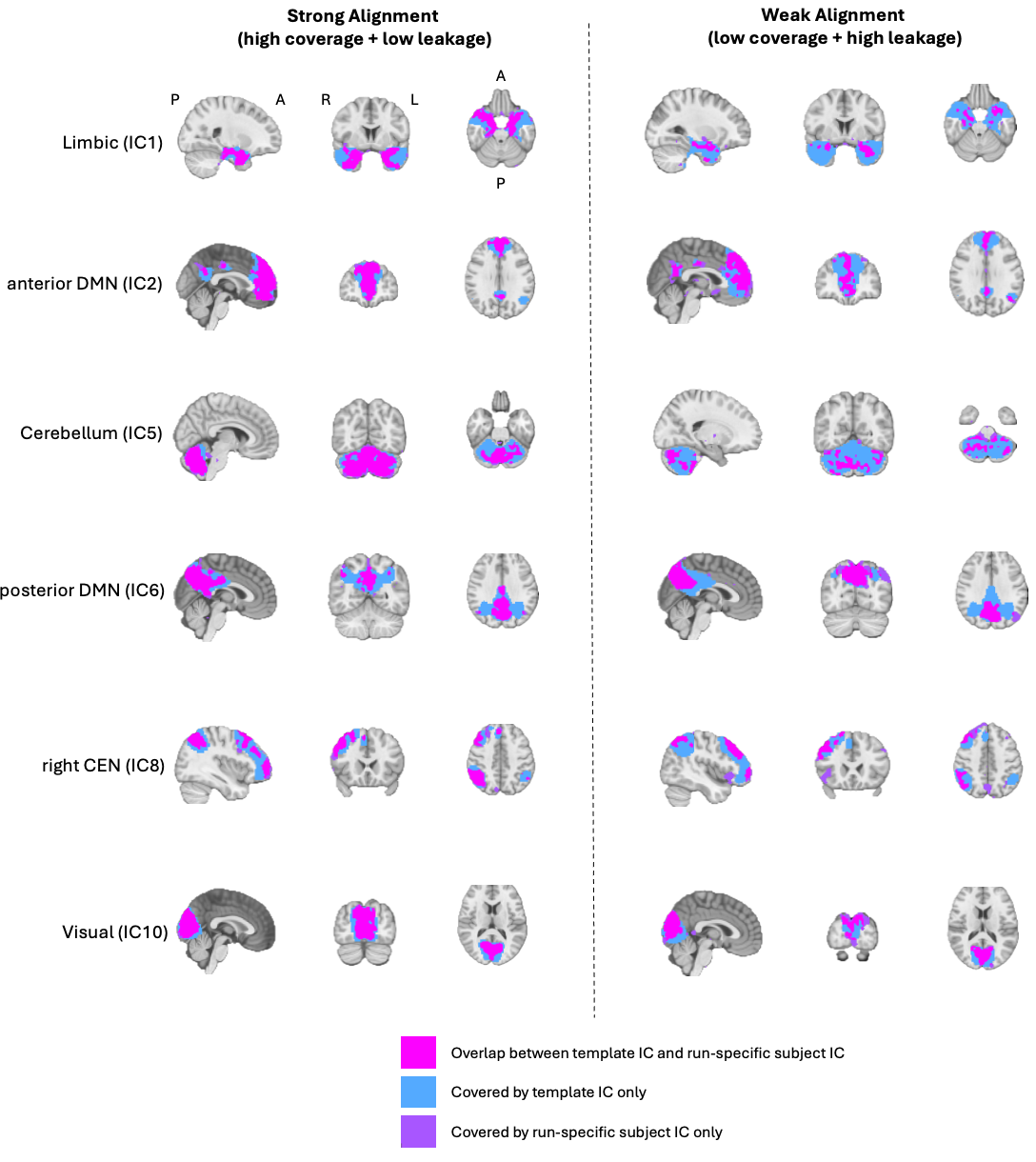

***Supplementary Figure 1:*** *Examples of strong and weak spatial correspondence between reference template ICs and run-specific subject ICs. Examples are shown for the six networks forming the four connections associated with overall EASE scores at the uncorrected threshold (p < 0.05) and examined in domain-level analyses: visual–right CEN, posterior DMN–right CEN, anterior DMN–right CEN, and limbic–cerebellar. For each network, the left column shows the run-specific IC with the strongest correspondence to its template (high coverage, low leakage) and the right column the run-specific IC with the weakest correspondence (low coverage, high leakage), selected from all runs of CHR and HC participants combined. Selection used the intensity-weighted coverage and leakage metrics defined in Supplementary Table 1, but maps are displayed as binarised suprathreshold regions (template z > 1.96; run-specific IC z > 2.3) on sagittal, coronal, and axial slices of a standard anatomical template. Magenta, overlap between the template and run-specific IC; blue, template only; purple, run-specific IC only. CEN, central executive network; CHR, clinical high risk; DMN, default mode network; EASE, Examination of Anomalous Self-Experience; HC, healthy controls; IC, independent component; A, anterior; P, posterior; L, left; R, right.*

### S3. Correspondence of reference templates with the Yeo 7 networks

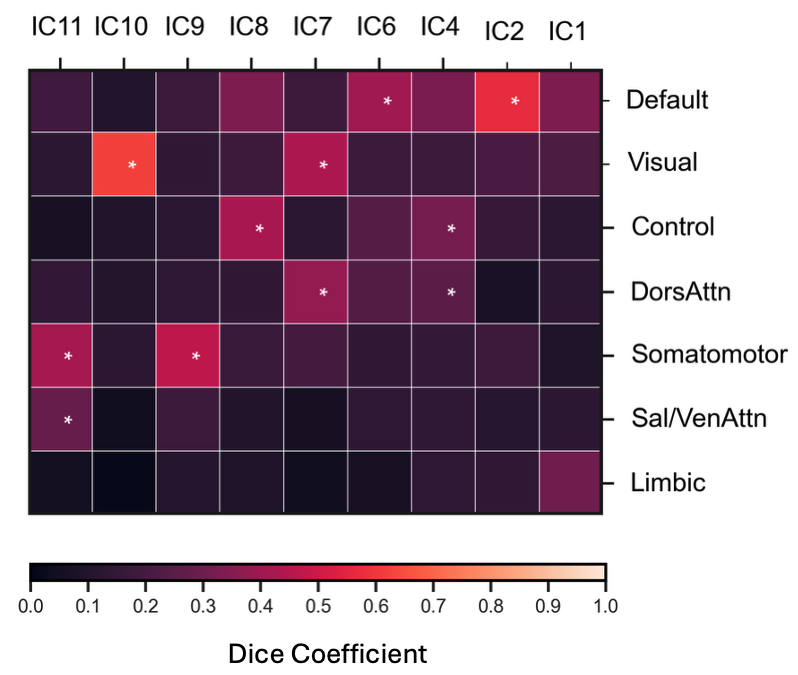
***Supplementary Figure 2:*** *Heatmap showing the spatial overlap between the cortical reference template ICs and the Yeo 7-network parcellation* ^6^*. Each cell shows the Dice coefficient between a template IC (columns) and a Yeo network (rows), computed with the Network Correspondence Toolbox* ^7^*; brighter colours indicate greater overlap. Asterisks mark significant correspondence (spin-test permutation p < 0.05, uncorrected). The subcortical (IC3) and cerebellar (IC5) ICs are not shown because the Yeo parcellation covers only the cerebral cortex. Exact values are given in Supplementary Table 2. Control, central executive network; Default, default mode network; DorsAttn, dorsal attention network; IC, independent component; Sal/VenAttn, salience/ventral attention network.*

**Supplementary Table 2:** Dice coefficients, with spin-test permutation p-values in parentheses, for spatial overlap between each cortical reference template IC (rows) and each Yeo network (columns). These values underlie Supplementary Figure 2; p-values are uncorrected, and p < 0.05 indicates significant correspondence. Abbreviations as in Supplementary Figure 2.

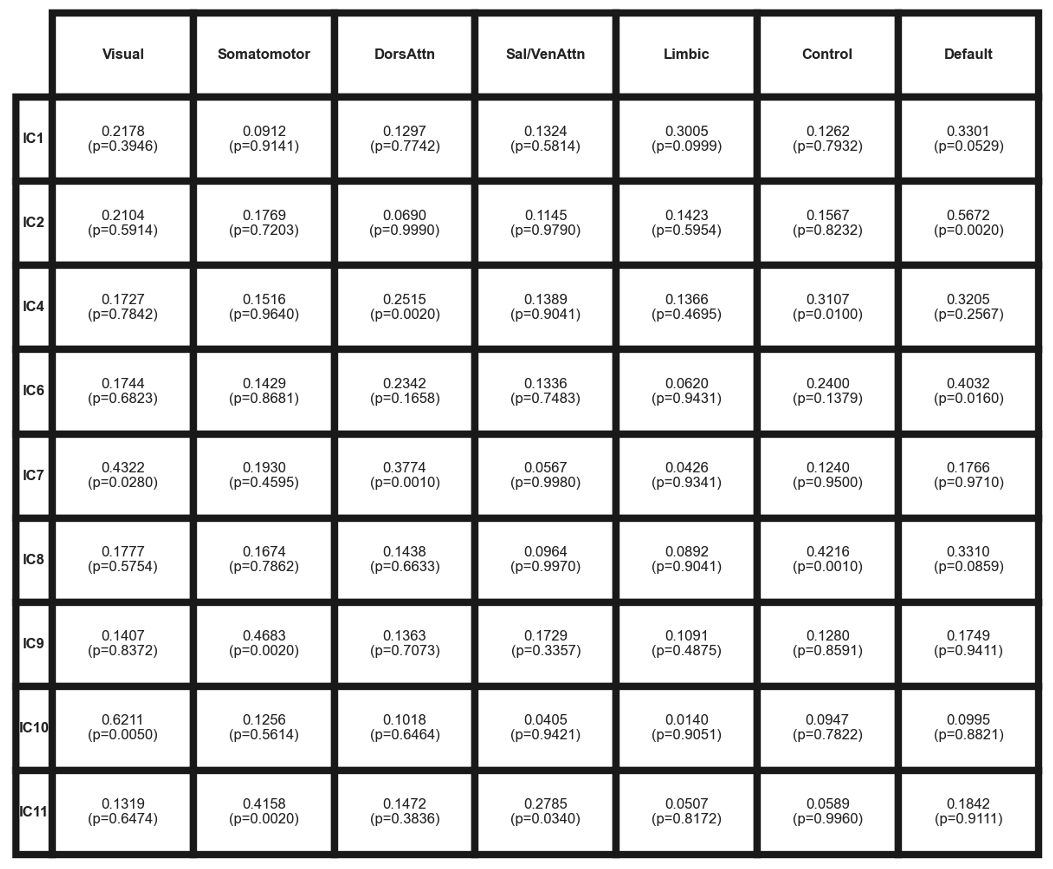

### References

### 1. Avants BB, Tustison N, Song G, Others. Advanced normalization tools (ANTS). *Insight J*. 2009;2(365):1-35. https://psychiatry.ucsd.edu/research/programs-centers/snl/_files/ants2.pdf

### 2. Smith SM, Jenkinson M, Woolrich MW, et al. Advances in functional and structural MR image analysis and implementation as FSL. *Neuroimage*. 2004;23 Suppl 1:S208-S219. doi:10.1016/j.neuroimage.2004.07.051

### 3. Andersson JLR, Skare S, Ashburner J. How to correct susceptibility distortions in spin-echo echo-planar images: application to diffusion tensor imaging. *Neuroimage*. 2003;20(2):870-888. doi:10.1016/S1053-8119(03)00336-7

### 4. Greve DN, Fischl B. Accurate and robust brain image alignment using boundary-based registration. *Neuroimage*. 2009;48(1):63-72. doi:10.1016/j.neuroimage.2009.06.060

### 5. Jenkinson M, Bannister P, Brady M, Smith S. Improved optimization for the robust and accurate linear registration and motion correction of brain images. *Neuroimage*. 2002;17(2):825-841. doi:10.1016/s1053-8119(02)91132-8

### 6. Yeo BTT, Krienen FM, Sepulcre J, et al. The organization of the human cerebral cortex estimated by intrinsic functional connectivity. *J Neurophysiol*. 2011;106(3):1125-1165. doi:10.1152/jn.00338.2011

### 7. Kong R, Spreng RN, Xue A, et al. A network correspondence toolbox for quantitative evaluation of novel neuroimaging results. *Nat Commun*. 2025;16(1):2930. doi:10.1038/s41467-025-58176-9
